# Prognostic performance of Stratipath Breast: A re-analysis with time to distant recurrence as endpoint

**DOI:** 10.64898/2026.12.29.26371692

**Authors:** Abhinav Sharma, Yinxi Wang, Constance Boissin, Stephanie Robertson, Johan Hartman, Mattias Rantalainen

## Abstract

Risk stratification of oestrogen receptor positive (ER+)/human epidermal growth factor receptor 2 negative (HER2-) breast cancer patients is central in clinical decision-making relating to adjuvant chemotherapy. To determine the prognostic performance of the artificial intelligence (AI)-based medical device Stratipath Breast with respect to time to distant recurrence, a re-analysis of a previously described retrospective population-representative study was performed. Time to distant recurrence is a critical endpoint related with breast cancer mortality risk.

A total of 2719 breast cancer patients with haematoxylin and eosin-stained whole slide images analysed with Stratipath Breast analyses that were included in a multi-site Swedish population-representative validation study, were re-analysed with respect to a different endpoint; distant recurrence-free interval (DRFI), and updated time-to-event data. Survival analyses using the Kaplan-Meier estimator as well as multivariable analyses using the Cox Proportional Hazards model were performed.

The Stratipath Breast risk category (high risk vs. low risk) was associated with DRFI in multivariable analysis in the population of all patients (hazard ratio (HR)=2.22, 95% confidence interval (CI)=1.44-3.42, p<0.001), in the ER+/HER2- subgroup (HR=2.10, 95% CI=1.34-3.30, p=0.001), in the LN0/ER+/HER2- subgroup (HR=2.88, 95% CI=1.43-5.79, p=0.003), and in the ER+/HER2-/NHG2 subgroup (HR=2.18, 95% CI=1.27-3.75, p=0.005).

This re-analysis of the retrospective validation study of Stratipath Breast confirmed significant independent prognostic value of the Stratipath risk categories with respect to DRFI in both the full population representative cohort and the clinically relevant subgroups considered.

## Introduction

Breast cancer is a heterogeneous disease. For the large group of oestrogen receptor positive (ER+)/human epidermal growth factor receptor 2 negative (HER2-) breast cancer, prognostic risk stratification provides information that is central for clinical decision-making in selecting patients with increased risk for recurrence that could benefit from adjuvant chemotherapy in addition to endocrine therapy alone. To reduce the uncertainty of the patient’s risk of disease progression, several risk stratification tools are used for decision support in clinical practice. In addition to routine clinicopathological factors, such as histological grading, lymph node status and tumour size, gene expression-based risk stratification assays have had an increasing use in the last decade to refine treatment decision-making for this patient group (1–3). More recently, artificial intelligence (AI)-based risk stratification solutions that analyse routine haematoxylin and eosin (H&E) histopathology whole slide images have become available for the same purpose, also including those with regulatory approved medical devices, which is a necessity for broad clinical implementation. These AI-based solutions offer a competing solution to gene expression-based assays (4–16). Compared to the gene expression assays, the AI-based precision diagnostic solutions have the benefit of offering a fast and cost-efficient alternative, without consuming any tumour tissue in the analysis.

Stratipath Breast (Stratipath, Solna, Sweden) is a CE-marked IVDR medical device that is in routine clinical use for AI-based risk stratification of early-stage invasive breast cancer using H&E whole slide images as input. Stratipath Breast provides prognostic information through low-risk to high-risk classification levels that are associated with the patient’s risk of recurrence. The prognostic performance has been validated in population-representative cohorts (6,8). Sharma *et al*. demonstrated independent prognostic value for Stratipath Breast binary risk categories and five-level risk groups, with relation to progression-free survival as primary endpoint defined as time to local recurrence, distant metastasis or contralateral tumours (6). Since risk of distant recurrence, given its direct association with breast cancer specific death, is a major determining factor for the recommendation of treatment with chemotherapy, we now perform a re-analysis of the cohort described in Sharma et al. (6), using distant recurrence-free interval (DRFI) as survival endpoint together with updated clinical follow-up data. Longer follow-up time reduces statistical uncertainty and increases power in the prognostic performance assessment, strengthening the clinical relevance.

## Methods

### Study materials

In this retrospective study, we used the same cohorts as previously described in Sharma *et al*. (6), which included cohorts from two sites in Sweden: Chime Breast KS Solna (N=1670) and SCAN-B (N=1049). Clinicopathological information and updated time-to-follow up data was retrieved from the National Quality Register for Breast Cancer (NKBC). The baseline cohort characteristics are reported in Supplementary Table 1. The median follow-up time in the updated clinical data was 9.39 years calculated using reverse Kaplan-Meier estimate.

### Statistical analyses

We re-evaluated the Stratipath Breast analysis with updated follow-up data from the previous study and considered distant recurrence-free interval (DRFI) as the survival endpoint. DRFI is defined as time to distant recurrence from time of diagnosis. The Stratipath Breast analysis results were retrieved from the previous study (6), which provided binary risk categories (low risk and high risk) and five-level risk groups. The absolute risk of distant recurrence at 5 and 10 years was reported using Kaplan-Meier estimates. The association between distant recurrence and binary risk categories, as well as 5-level risk groups, from Stratipath Breast was observed using Cox Proportional Hazards (PH) model for univariable and multivariable analyses. The time-to-event analysis was performed using the *survival* package in R (17). All statistical analyses were performed in R version 4.5.0 using Rstudio version 2026.5.1.225 (18). A *P*-value < 0.05 was considered as statistically significant in all the analyses.

## Results

### Prognostic stratification by Stratipath Breast risk categories

First, we evaluated the prognostic stratification based on the Stratipath Breast risk categories in all patients and in the ER+/HER2- patient subgroup. We observed a significant difference in DRFI rate over time between the Stratipath Breast low- and high-risk categories among all patients (log-rank *p*<0.0001), as well as in the ER+/HER2- patient subgroup (log-rank *p*<0.0001) (Figure 1a and 1c). In multivariable Cox PH analysis, adjusting for established clinical covariates, the estimated hazard ratio (HR) for DRFI between the low- and high-risk categories was 2.22 (95% confidence interval (CI): 1.44-3.42, *p*<0.001) among all patients (Figure 1b), and 2.10 (95% CI: 1.34-3.30, *p*=0.001) in the ER+/HER2- patient subgroup (Figure 1d). Tumour size (>=20 mm) (HR=3.85, 95% CI: 2.50-5.95, *p*<0.001) and positive lymph node status (HR=2.16, 95% CI: 1.46-3.21, *p*<0.001) were independently associated with DRFI in all patients, and similarly in ER+/HER2- subgroup with HR 4.01 (95% CI: 2.42-6.66, *p*<0.001) and 2.51 (95% CI: 1.57-4.00, *p*<0.001), respectively.

**Figure 1.**
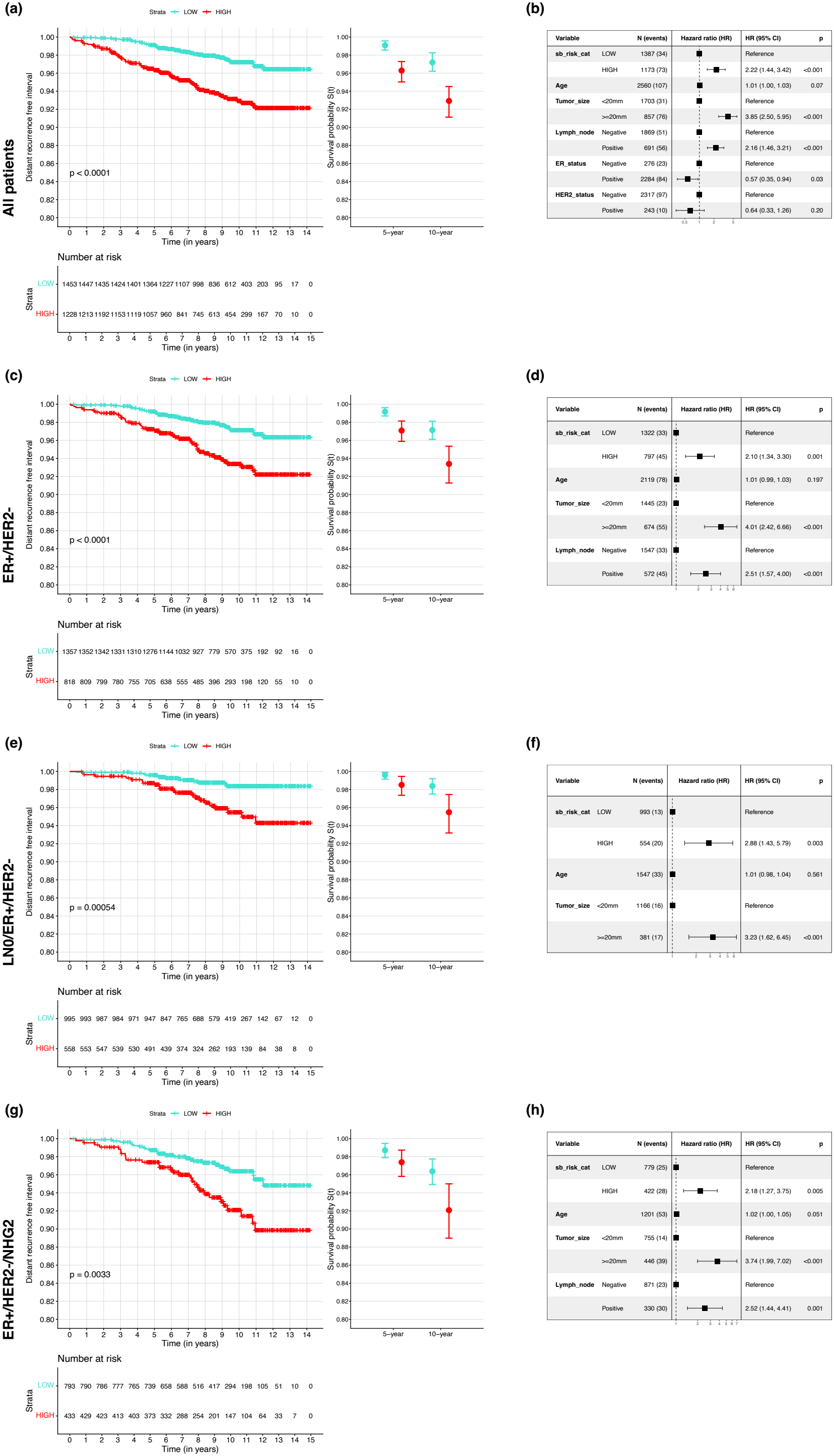
Prognostic stratification of patients based on Stratipath LOW and HIGH risk categories and DRFI as the outcome in all patients and ER+/HER2- patient subgroups. Kaplan-Meier curves with estimated DRFI probabilities and bootstrapped 95% CI for **(a)** all patients, **(c)** ER+/HER2-, **(e)** LN0/ER+/HER2-, and **(g)** NHG2/ER+/HER2- patient subgroups. Multivariable Cox Proportional Hazards regression analysis of the association between Stratipath Breast risk categories and DRFI for **(b)** all patients, **(d)** ER+/HER2-, **(f)** LN0/ER+/HER2-, and **(h)** NHG2/ER+/HER2- patient subgroups. CI = Confidence Interval, DRFI = distant recurrence-free interval, ER = oestrogen receptor, HER2 = human epidermal growth factor receptor 2, LN0 = lymph node negative, NHG2 = Nottingham histological grade 2

Next, we evaluated the prognostic performance of Stratipath Breast in the clinically relevant subgroup of lymph node negative (LN0) and intermediate-risk ER+/HER2- patient subgroups (LN0/ER+/HER2- and NHG2/ER+/HER2-). We observed a significant difference in the DRFI rate over time between the Stratipath Breast low- and high-risk categories in the Kaplan-Meier curves (log-rank *p*=0.00054 and log-rank *p*=0.0033, respectively) (Figure 1e and 1g). In multivariable Cox PH analysis, we observed a HR for DRFI of 2.88 (95% CI: 1.43-5.79, *p*=0.003) in the LN0/ER+/HER2- subgroup (Figure 1f), and a HR of 2.18 (95% CI: 1.27-3.75, *p*=0.005) in the NHG2/ER+/HER2- subgroup (Figure 1h).

### Association of DRFI with five-level risk groups from Stratipath Breast

Further, we assessed the prognostic stratification of the Stratipath Breast risk groups (see Sharma *et al*. (6)). We observed a significant difference in the DRFI rate over time between the five level risk groups in all patients (log-rank *p*<0.0001), in the ER+/HER2- subgroup (log-rank *p*=0.0004), in the LN0/ER+/HER2- subgroup (log-rank *p*=0.00055) and in the NHG2/ER+/HER2- subgroup (log-rank *p*=0.023) (Figure 2a, 2c, 2e and 2g).

**Figure 2.**
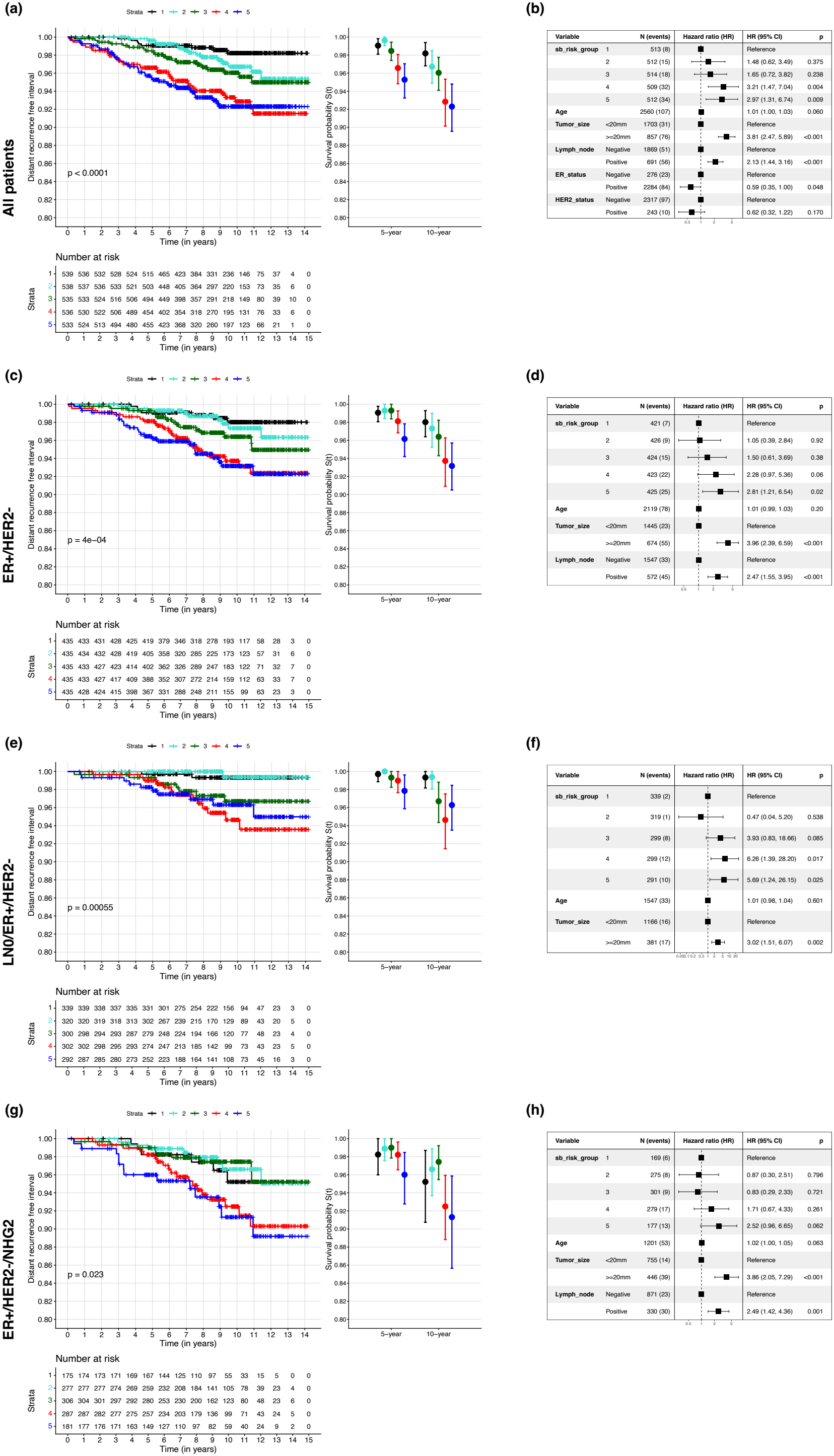
Prognostic risk stratification of the patients based on Stratipath Breast risk groups and DRFI as the outcome. Kaplan-Meier curves and estimated DRFI probabilities at 5 and 10 years in **(a)** all patients, **(c)** ER+/HER2-, **(e)** LN0/ER+/HER2-, and **(g)** ER+/HER2-/NHG2 patient subgroups. Multivariable Cox PH regression analysis to observe the association between risk groups and DRFI in **(b)** all patients, **(d)** ER+/HER2-, **(f)** LN0/ER+/HER2-, **(h)** ER+/HER2-/NHG2 patient subgroups. CI = confidence interval, DRFI = distant recurrence-free interval, ER = oestrogen receptor, HER2 = human epidermal growth factor receptor 2, LN0 = lymph node negative, NHG2 = Nottingham histological grade 2

In multivariable Cox PH analysis with the risk group 1 as the reference, for all patients, we observed a significant association of DRFI with the risk groups 4 and 5 (HR=3.21, 95% CI: 1.47-7.04, *p*=0.004 and HR=2.97, 95% CI: 1.31-6.74, *p*=0.009, respectively) (Figure 2b). In the ER+/HER2- patient subgroup, the adjusted HR was 2.81 (95% CI: 1.21-6.54, *p*=0.02) for the risk group 5 (Figure 2d). Since there are only 2 events present in the reference group, we observed inflated statistically significant HRs for risk groups 4 and 5 in the LN0/ER+/HER2- subgroup (Figure 2f). In the NHG2/ER+/HER2- subgroup, risk groups 4 and 5 had HR point estimates of 1.71 and 2.52, respectively, but did not reach statistical significance (*p*>0.05) (Figure 2h).

### Absolute risk of distant recurrence

Lastly, we estimated the absolute risk of distant recurrence at 5 and 10 years using the Kaplan-Meier estimator, for both the binary risk categories and the five-level risk groups (Figure 3, Supplementary Table 2). For the Stratipath Breast low-risk category, the absolute risk of distant recurrence was 0.9% (95% CI: 0.4-1.5) at 5 years and 2.8% (95% CI: 1.9-3.8) at 10 years among all patients, 0.8% (95% CI: 0.4-1.3) and 2.9% (95% CI: 1.9-3.9) in the ER+/HER2- subgroup, 0.4% (95% CI: 0.1-0.9) and 1.6% (95% CI: 0.8-2.5) in the LN0/ER+/HER2- subgroup, and 1.3% (95% CI: 0.5-2.1) and 3.6% (95% CI: 2.2-5.3) in the NHG2/ER+/HER2- subgroup, respectively. For the high-risk category, the corresponding estimates were 3.7% (95% CI: 2.7-4.9) at 5 years and 7.1% (95% CI: 5.4-8.8) at 10 years among all patients, 2.9% (95% CI: 1.9-4.2) and 6.6% (95% CI: 4.8-8.5) in the ER+/HER2- subgroup, 1.5% (95% CI: 0.5-2.6) and 4.5% (95% CI: 2.5-6.8) in the LN0/ER+/HER2- subgroup, and 2.6% (95% CI: 1.2-4.2) and 7.9% (95% CI: 5.2-11.0) in the NHG2/ER+/HER2- subgroup, respectively.

**Figure 3.**
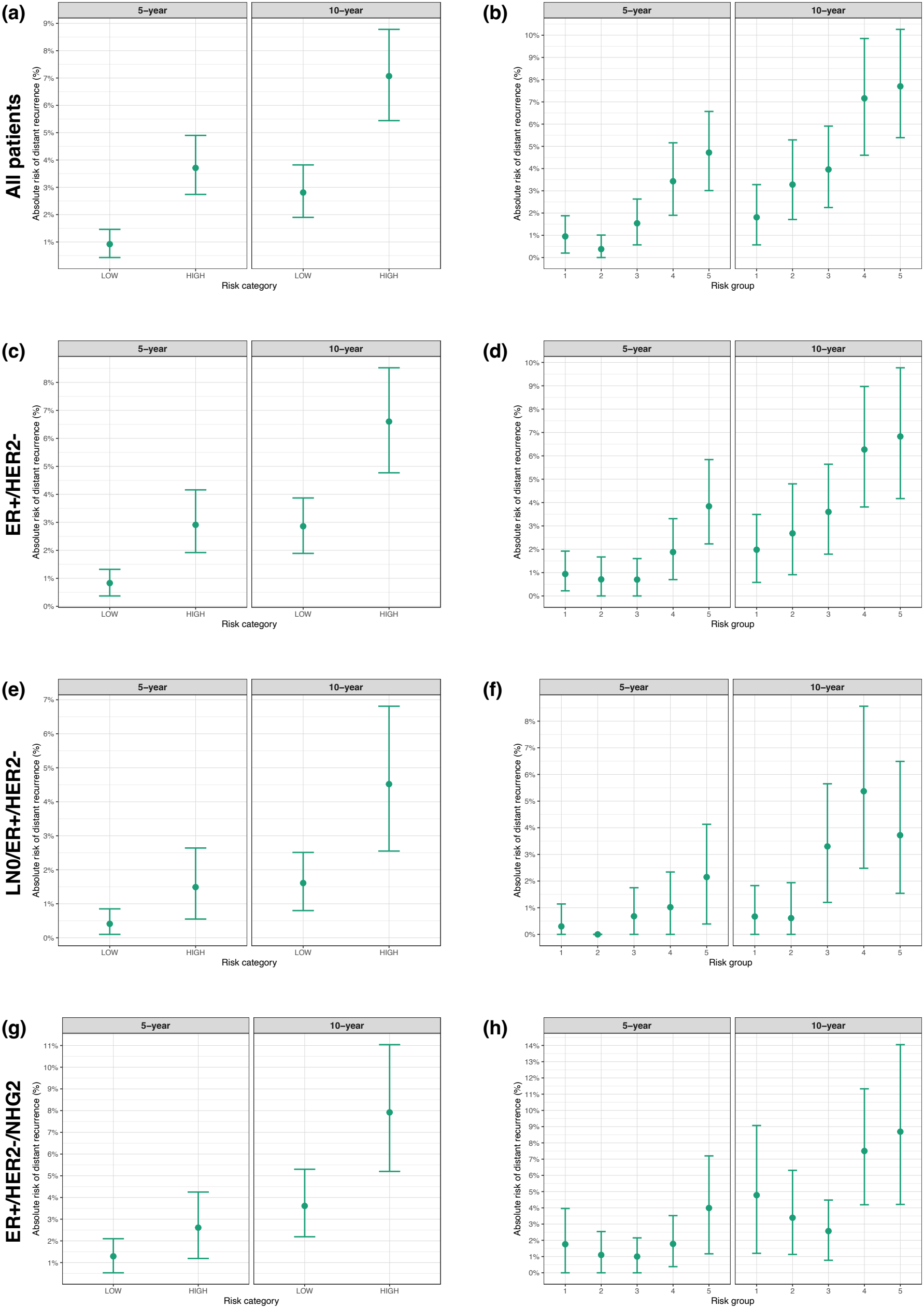
Absolute risk of distant recurrence at 5 and 10 years for both Stratipath Breast risk category (LOW and HIGH) and risk group (1-5), with bootstrapped 95% CI using Kaplan Meier estimates for **(a, b)** all patients, **(c, d)** ER+/HER2-, **(e, f)** LN0/ER+/HER2- and **(g, h)** ER+/HER2-/NHG2 patient subgroups in each row. CI = confidence interval, DRFI = distant recurrence-free interval, ER = oestrogen receptor, HER2 = human epidermal growth factor receptor 2, LN0 = lymph node negative, NHG2 = Nottingham histological grade 2

In the five-level risk groups, the absolute risk of distant recurrence at 10 years increased from 1.8% (95% CI: 0.6-3.3) in the risk group 1 to 7.7% (95% CI: 5.4-10.3) in the risk group 5 among all patients, and from 2.0% (95% CI: 0.6-3.5) to 6.8% (95% CI: 4.2-9.8) in the ER+/HER2- subgroup. The corresponding 10-year estimates increased from 0.7% (95% CI: 0.0–1.8) to 3.7% (95% CI: 1.5–6.5) in the LN0/ER+/HER2- subgroup and from 4.8% (95% CI: 1.2-9.1) to 8.7% (95% CI: 4.2-14.1) in the NHG2/ER+/HER2- subgroup (Figure 3, Supplementary Table 2).

## Discussion

In this study, we re-analysed the data from Sharma et al., (6) a large population-representative validation study of the prognostic performance of Stratipath Breast with distant recurrence-free interval (DRFI) as survival endpoint. Further, we estimated the absolute risk of distant recurrence in the full study and in clinically relevant breast cancer subgroups.

Independent prognostic value was demonstrated for Stratipath Breast binary risk categories in relation to DRFI across all clinically relevant subgroups after adjusting for clinicopathological factors, with high-risk patients showing an approximately two-fold increased hazard of distant recurrence among all patients (HR=2.22, 95% CI: 1.44-3.42, p<0.001), in the ER+/HER2− subgroup (HR=2.10, 95% CI: 1.34-3.30, p=0.001), in the LN0/ER+/HER2- subgroup (HR=2.88, 95% CI: 1.43-5.79, p=0.003) and in the NHG2/ER+/HER2− subgroup (HR=2.18, 95% CI: 1.27–3.75, p=0.005). Stratipath Breast remained independently associated with DRFI in multivariable analysis adjusting for tumour size and lymph node status, indicating that the Stratipath Breast risk categories capture independent prognostic information beyond these routine clinicopathological variables. In the 5-level risk group stratification of patients, we observed significant association of risk group 4 and 5 with distant recurrence relative to risk group 1 in all patients (HR=3.21, 95% CI: 1.47-7.04, p=0.004 and HR=2.97, 95% CI: 1.31-6.74, p=0.009, respectively) and the significant association of the risk group 5 with distant recurrence in the ER+/HER2- subgroup (HR=2.81, 95% CI: 1.21-6.54, p=0.02). These results are consistent with and an extension of the previous validation study, where the prognostic value for Stratipath Breast still persists when restricted to a more clinically relevant survival endpoint and also confirmed here over longer follow-up time.

We observed a significant increase in the absolute risk of distant recurrence between Stratipath Breast low and high-risk categories. In the ER+/HER2- patient subgroup, the absolute risk of distant recurrence increased from 0.8% in Stratipath low-risk patients to 2.9% in Stratipath high-risk patients at 5 years, and from 2.9% to 6.6% at 10 years. Notably, the low-risk category maintained a low absolute risk of distant recurrence, even at 10 years.

## Conclusion

In this updated re-analysis of a multi-site retrospective population-representative study for the prognostic validation of the AI-based medical device Stratipath Breast, we have confirmed significant prognostic performance considering longer follow-up period and with DRFI as endpoint. This reaffirms and adds evidence for the prognostic risk-stratification value of Stratipath Breast.

## Data Availability

Due to local data protection legislation, data cannot be made public since it contains sensitive patient information.

## Acknowledgements

The authors acknowledge patients, clinicians, and hospital staff participating in the SCAN-B study, the staff at the central SCAN-B laboratory at the Division of Oncology, Lund University, the Swedish National Breast Cancer Quality Registry (NKBC), Regional Cancer Center South and the South Swedish Breast Cancer Group (SSBCG). We also acknowledge the help and support from Dr Johan Vallon-Christersson at Lund University (Sweden) with the preparation of clinicopathological information for the SCAN-B study. SCAN-B was funded by the Swedish Cancer Society, the Mrs. Berta Kamprad Foundation, the Lund-Lausanne L2-Bridge/Biltema Foundation, the Mats Paulsson Foundation, and Swedish governmental funding (ALF). Stratipath AB provided the Stratipath Breast analysis.

## Author contributions

AS performed statistical analysis and computing, visualisation, drafted and edited the manuscript. YW and CB contributed to data preparation, and editing of the draft manuscript. SR contributed to preparing and editing of the draft manuscript. JH conceived and conceptualised the study, contributed to preparing and editing of the draft manuscript, and provided resources and supervision. MR conceived, conceptualised and directed the study, contributed to preparing and editing of the draft manuscript, and provided resources and supervision. All authors approved of the final manuscript.

## Ethics approval and consent to participate

The study has approval from the Swedish Ethical Review Authority (2017/2106-31, with amendments 2018/1462-32 and 2019-02336). The study was performed in accordance with the Declaration of Helsinki. No additional informed consent was required in accordance with ethical approval in this non-interventional collection and analysis of data from patient records.

## References

1. Andre F, Ismaila N, Allison KH, Barlow WE, Collyar DE, Damodaran S, et al. Biomarkers for adjuvant endocrine and chemotherapy in early-stage breast cancer: ASCO guideline update. J Clin Oncol. 2022 June 1;40(16):1816–37.

2. Burstein HJ, Curigliano G, Gnant M, Loibl S, Regan MM, Loi S, et al. Tailoring treatment to cancer risk and patient preference: the 2025 St Gallen International Breast Cancer Consensus Statement on individualizing therapy for patients with early breast cancer. Ann Oncol. 2025 Dec 1;36(12):1433–46.

3. Loibl S, André F, Bachelot T, Barrios CH, Bergh J, Burstein HJ, et al. Early breast cancer: ESMO Clinical Practice Guideline for diagnosis, treatment and follow-up. Ann Oncol. 2024 Feb 1;35(2):159–82.

4. Matthews GA, McGenity C, Bansal D, Treanor D. Public evidence on AI products for digital pathology. NPJ Digit Med. 2024 Oct 25;7(1):300.

5. Marra A, Morganti S, Pareja F, Campanella G, Bibeau F, Fuchs T, et al. Artificial intelligence entering the pathology arena in oncology: current applications and future perspectives. Ann Oncol. 2025 July 1;36(7):712–25.

6. Sharma A, Lövgren SK, Eriksson KL, Wang Y, Robertson S, Hartman J, et al. Validation of an AI-based solution for breast cancer risk stratification using routine digital histopathology images. Breast Cancer Res. 2024 Aug 14;26(1):123.

7. Wang Y, Sun W, Karlsson E, Kang Lövgren S, Ács B, Rantalainen M, et al. Clinical evaluation of deep learning-based risk profiling in breast cancer histopathology and comparison to an established multigene assay. Breast Cancer Res Treat. 2024 July;206(1):163–75.

8. Pouplier SS, Sharma A, Ruusuvuori P, Hartman J, Jensen MB, Ejlertsen B, et al. Validation of a deep learning-based AI model for breast cancer risk stratification in postmenopausal ER+/HER2-breast cancer patients. Breast. 2026 Feb 1;85(104671):104671.

9. Witowski J, Zeng KG, Cappadona J, Elayoubi J, Choucair K, Chiru ED, et al. Multi-modal AI for comprehensive breast cancer prognostication. Nat Commun. 2026 May 20;17(1):5879.

10. Garberis I, Gaury V, Saillard C, Drubay D, Elgui K, Schmauch B, et al. Deep learning assessment of metastatic relapse risk from digitized breast cancer histological slides. Nat Commun. 2025 July 1;16(1):5876.

11. Fernandez G, Prastawa M, Madduri AS, Scott R, Marami B, Shpalensky N, et al. Development and validation of an AI-enabled digital breast cancer assay to predict early-stage breast cancer recurrence within 6 years. Breast Cancer Res. 2022 Dec 20;24(1):93.

12. Masud SF, Mark N, Goss T, Malinowski D, Schnitt SJ, Sparano JA, et al. U.S. payer budget impact of using an AI-augmented cancer risk discrimination digital histopathology platform to identify high-risk of recurrence in women with early-stage invasive breast cancer. J Med Econ. 2024 Jan;27(1):972–81.

13. Westenend PJ, Meurs C, Fernandez G, Prastawa M, Madduri AS, Feliz A, et al. External validation of precisebreast, a digital prognostic test for predicting breast cancer recurrence, in an early-stage cohort from the Netherlands. Breast Cancer Res. 2025 Aug 20;27(1):152.

14. Kates-Harbeck D, Kreipe H, Gluz O, Christgen M, Kuemmel S, Graeser M, et al. Multimodal artificial intelligence model from baseline histopathology adds prognostic information for distant recurrence assessment in hormone receptor-positive/human epidermal growth factor receptor 2-negative early breast cancer. JCO Clin Cancer Inform. 2025 Nov;9(9):e2400287.

15. Bidard FC, Gessain G, Bachelot T, Frechin L, Vincent-Salomon A, Drubay D, et al. Identifying patients with low relapse rate despite high-risk estrogen receptor-positive/human epidermal growth factor receptor 2-negative early breast cancer: Development and validation of a clinicopathologic assay. J Clin Oncol. 2025 Oct 1;43(28):3090–101.

16. Shamai G, Cohen S, Binenbaum Y, Sabo E, Cretu A, Mayer C, et al. Deep learning on histopathological images to predict breast cancer recurrence risk and chemotherapy benefit: a multicentre, model development and validation study. Lancet Oncol. 2026 Apr 1;27(4):512–26.

17. Therneau TM. A Package for Survival Analysis in R [Internet]. 2023. Available from: https://CRAN.R-project.org/package=survival

18. Posit team. RStudio: Integrated Development Environment for R [Internet]. Boston, MA: Posit Software, PBC; 2026. Available from: http://www.posit.co/

