## Supplementary Tables 1-2 for "Prognostic performance of Stratipath Breast: A re-analysis with time to distant recurrence as endpoint"

*Corresponding author: Mattias Rantalainen
Email: mattias.rantalainen@ki.se


**Table of contents:**


**Supplementary Table 1:** Baseline characteristics of Chime Breast KS Solna and SCAN-B Lund cohort.

**Supplementary Table 2:** Absolute risk of distant recurrence for Stratipath Breast risk categories (LOW and HIGH) and five-level risk groups across different patient subgroups.

**Supplementary Table 1:** Baseline characteristics of Chime Breast KS Solna and SCAN-B Lund cohort.

| | **Chime breast KS Solna (N=1670)** | **SCAN-B (N=1049)** | **Overall (N=2719)** |
|---|---|---|---|
| **Age** | | | |
| Mean (SD) | 61.3 (12.3) | 65.1 (12.4) | 62.8 (12.5) |
| Median [Min, Max] | 63.0 [29.0, 94.0] | 65.0 [30.0, 95.0] | 65.0 [29.0, 95.0] |
| Missing | 38 (2.3%) | 0 (0%) | 38 (1.4%) |
| **Tumour size** | | | |
| <20mm | 1071 (64.1%) | 706 (67.3%) | 1777 (65.4%) |
| >=20mm | 550 (32.9%) | 332 (31.6%) | 882 (32.4%) |
| Missing | 49 (2.9%) | 11 (1.0%) | 60 (2.2%) |
| **Lymph node** | | | |
| Negative | 1196 (71.6%) | 716 (68.3%) | 1912 (70.3%) |
| Positive | 410 (24.6%) | 298 (28.4%) | 708 (26.0%) |
| Missing | 64 (3.8%) | 35 (3.3%) | 99 (3.6%) |
| **Grade (NHG)** | | | |
| 1 | 358 (21.4%) | 220 (21.0%) | 578 (21.3%) |
| 2 | 860 (51.5%) | 512 (48.8%) | 1372 (50.5%) |
| 3 | 414 (24.8%) | 315 (30.0%) | 729 (26.8%) |
| Missing | 38 (2.3%) | 2 (0.2%) | 40 (1.5%) |
| **ER status** | | | |
| Negative | 183 (11.0%) | 106 (10.1%) | 289 (10.6%) |
| Positive | 1442 (86.3%) | 940 (89.6%) | 2382 (87.6%) |
| Missing | 45 (2.7%) | 3 (0.3%) | 48 (1.8%) |
| **PR status** | | | |
| Negative | 445 (26.6%) | 272 (25.9%) | 717 (26.4%) |
| Positive | 1179 (70.6%) | 775 (73.9%) | 1954 (71.9%) |
| Missing | 46 (2.8%) | 2 (0.2%) | 48 (1.8%) |
| **HER2 status** | | | |
| Negative | 1433 (85.8%) | 949 (90.5%) | 2382 (87.6%) |
| Positive | 159 (9.5%) | 90 (8.6%) | 249 (9.2%) |
| Missing | 78 (4.7%) | 10 (1.0%) | 88 (3.2%) |

| | | | |
|---|---|---|---|
| **Ki67 status** | | | |
| Low | 476 (28.5%) | 421 (40.1%) | 897 (33.0%) |
| High | 526 (31.5%) | 420 (40.0%) | 946 (34.8%) |
| Missing | 668 (40.0%) | 208 (19.8%) | 876 (32.2%) |
| **Stratipath Breast risk categories** | | | |
| LOW | 979 (58.6%) | 491 (46.8%) | 1470 (54.1%) |
| HIGH | 691 (41.4%) | 558 (53.2%) | 1249 (45.9%) |
| **DRFI in years** | | | |
| Mean (SD) | 9.39 (2.98) | 8.11 (2.63) | 8.89 (2.92) |
| Median [Min, Max] | 9.90 [0.222, 14.2] | 8.13 [0.0657, 13.3 | 9.23 [0.0657, 14.2] |
| Missing | 38 (2.3%) | 0 (0%) | 38 (1.4%) |
| **DRFI status** | | | |
| 0 | 1606 (96.2%) | 1002 (95.5%) | 2608 (95.9%) |
| 1 | 64 (3.8%) | 47 (4.5%) | 111 (4.1%) |

**Supplementary Table 2:** Absolute risk of distant recurrence for Stratipath Breast risk categories (LOW and HIGH) and five-level risk groups across different patient subgroups.

| Subgroup | Risk stratification | Risk category /group | Absolute Risk at 5 yrs (%) (95% CI) | Absolute Risk at 10 yrs (%) (95% CI) |
|---|---|---|---|---|
| All patients | 2-level | LOW | 0.9 (0.4–1.5) | 2.8 (1.9–3.8) |
| All patients | 2-level | HIGH | 3.7 (2.7–4.9) | 7.1 (5.4–8.8) |
| All patients | 5-level | 1 | 0.9 (0.2–1.9) | 1.8 (0.6–3.3) |
| All patients | 5-level | 2 | 0.4 (0.0–1.0) | 3.3 (1.7–5.3) |
| All patients | 5-level | 3 | 1.5 (0.6–2.6) | 4.0 (2.2–5.9) |
| All patients | 5-level | 4 | 3.4 (1.9–5.2) | 7.2 (4.6–9.8) |
| All patients | 5-level | 5 | 4.7 (3.0–6.6) | 7.7 (5.4–10.3) |
| ER+/HER2- | 2-level | LOW | 0.8 (0.4–1.3) | 2.9 (1.9–3.9) |
| ER+/HER2- | 2-level | HIGH | 2.9 (1.9–4.2) | 6.6 (4.8–8.5) |

| | | | | |
|---|---|---|---|---|
| ER+/HER2- | 5-level | 1 | 0.9 (0.2–1.9) | 2.0 (0.6–3.5) |
| ER+/HER2- | 5-level | 2 | 0.7 (0.0–1.7) | 2.7 (0.9–4.8) |
| ER+/HER2- | 5-level | 3 | 0.7 (0.0–1.6) | 3.6 (1.8–5.6) |
| ER+/HER2- | 5-level | 4 | 1.9 (0.7–3.3) | 6.3 (3.8–9.0) |
| ER+/HER2- | 5-level | 5 | 3.8 (2.2–5.8) | 6.8 (4.2–9.8) |
| ER+/HER2-/NHG2 | 2-level | LOW | 1.3 (0.5–2.1) | 3.6 (2.2–5.3) |
| ER+/HER2-/NHG2 | 2-level | HIGH | 2.6 (1.2–4.2) | 7.9 (5.2–11.0) |
| ER+/HER2-/NHG2 | 5-level | 1 | 1.8 (0.0–4.0) | 4.8 (1.2–9.1) |
| ER+/HER2-/NHG2 | 5-level | 2 | 1.1 (0.0–2.5) | 3.4 (1.1–6.3) |
| ER+/HER2-/NHG2 | 5-level | 3 | 1.0 (0.0–2.1) | 2.6 (0.8–4.5) |
| ER+/HER2-/NHG2 | 5-level | 4 | 1.8 (0.4–3.5) | 7.5 (4.2–11.3) |
| ER+/HER2-/NHG2 | 5-level | 5 | 4.0 (1.2–7.2) | 8.7 (4.2–14.1) |
| LN0/ER+/HER2- | 2-level | LOW | 0.4 (0.1–0.9) | 1.6 (0.8–2.5) |
| LN0/ER+/HER2- | 2-level | HIGH | 1.5 (0.5–2.6) | 4.5 (2.5–6.8) |
| LN0/ER+/HER2- | 5-level | 1 | 0.3 (0.0–1.1) | 0.7 (0.0–1.8) |
| LN0/ER+/HER2- | 5-level | 2 | 0.0 (0.0–0.0) | 0.6 (0.0–1.9) |
| LN0/ER+/HER2- | 5-level | 3 | 0.7 (0.0–1.8) | 3.3 (1.2–5.7) |
| LN0/ER+/HER2- | 5-level | 4 | 1.0 (0.0–2.3) | 5.4 (2.5–8.6) |
| LN0/ER+/HER2- | 5-level | 5 | 2.1 (0.4–4.1) | 3.7 (1.5–6.5) |
